# Vegetation, Building Coverage, and Cardiometabolic Disease: A Satellite Image Segmentation Study in Seven U.S. Cities

**DOI:** 10.64898/2026.12.11.26370254

**Authors:** Karan Bahl, Tong Zhang, Sai Rahul Ponnana, Jean-Eudes Dazard, Santosh Kumar Sirasapalli, Haitham Khraishah, Weichuan Dong, Sadeer Al-Kindi, Salil V. Deo, Sanjay Rajagopalan, Zhuo Chen

**Author notes:** **Corresponding author**: Zhuo Chen, PhD, Cardiovascular Research Institute, Case Western Reserve University, 10900 Euclid Avenue, Cleveland, OH 44106, USA.

## Abstract

**Background:** Greenspace has been associated with lower cardiometabolic risk, although findings remain inconsistent. These associations may be modified by building density, which can exacerbate heat exposure and air pollution. However, vegetation, commonly assessed using the Normalized Difference Vegetation Index (NDVI), and building density are typically derived from separate datasets with potentially mismatched spatial resolutions.

**Objectives:** To test, using segmentation of high-resolution satellite imagery, whether building coverage modifies the association between vegetation and tract-level cardiometabolic disease prevalence.

**Methods:** In this cross-sectional study, the zero-shot Segment Anything Model 3 classified 31,723 satellite image tiles (2019–2020) from 787 census tracts in seven U.S. cities into vegetation, building, and road coverage. Against 50 manually corrected tiles, pooled intersection-over-union was 0.91. Outcomes were CDC PLACES 2021 modeled prevalence of coronary heart disease (CHD), stroke, and chronic kidney disease (CKD). Linear models of log-transformed prevalence adjusted for nine socioeconomic covariates and city fixed effects. Interactions were tested with a wild cluster bootstrap.

**Results:** The association between vegetation and CHD prevalence depended on building coverage (interaction p = 0.014). At the 90th percentile of building coverage, each 1-SD increase in vegetation was associated with 4.6% lower CHD prevalence (95% CI: 1.2%, 7.9%); at the 10th percentile of building coverage, the association was near null. Stroke and CKD showed consistent interactions (p = 0.018 and p = 0.014), although their associations at high building coverage were not significant. Income did not modify the vegetation association (p ≥ 0.39). All three interactions held in every leave-one-city-out model. NDVI was weakly correlated with segmented vegetation (r = 0.25) and showed no such interaction (p ≥ 0.50).

**Discussion:** Vegetation was associated with lower CHD prevalence mainly in densely built tracts, a pattern detected with segmented vegetation but not with NDVI. Segmenting high-resolution imagery may improve greenspace assessment in dense urban areas.

## Introduction

Cardiometabolic diseases remain leading causes of morbidity and mortality in the United States,^1^ and their burden varies widely across neighborhoods and regions.^2–8^ Greenspace is a modifiable feature of the residential environment that has been linked to cardiometabolic health. In a meta-analysis of cohort studies, each 0.1 increase in the Normalized Difference Vegetation Index (NDVI) was associated with 4% lower all-cause mortality (HR = 0.96; 95% CI: 0.94, 0.97).^9^ Higher greenness has also been associated with lower cardiovascular risk and lower prevalence of hypertension, dyslipidemia, and diabetes.^10–12^ These associations are usually attributed to three groups of pathways: reducing harm from air pollution, noise, and heat; building capacities through physical activity and social cohesion; and restoring capacities through stress recovery.^13^ Findings have nevertheless varied across studies and settings, and systematic reviews have rated the overall strength of this evidence as limited, citing concerns that include bias in how exposures are classified.^14,15^

Part of this inconsistency may reflect how greenspace is measured. Most studies rely on NDVI or on coarse land-use/land-cover classifications. NDVI summarizes photosynthetic activity within each pixel. It does not distinguish street-tree canopy from mowed turf grass. At the 30- to 250-m resolution of commonly used satellite products, a pixel in a built-up area also mixes vegetation with roofs and pavement, so small vegetation patches are poorly resolved.^16^ Urban land is more completely described as a mixture of vegetation, impervious surfaces, and soil,^17^ components that a single greenness index cannot separate. These distinctions matter because the pathways depend on different properties of vegetation. Tree cover lowers urban land surface temperatures two to four times more than treeless green space.^18^ A nationwide street-view study found that tree exposure was associated with lower cardiovascular risk and grass with higher risk, whereas NDVI showed no association.^19^ Recent work has therefore called for moving beyond general greenness^20^ toward measures that separate vegetation from the built surfaces around it.

A second limitation is that greenness is usually analyzed without regard to the urban form around it. If vegetation acts largely by offsetting harmful exposures, its health relevance should depend on how concentrated those exposures are. Urban air temperature rises with impervious cover and falls with tree canopy, with the two acting jointly at the scale of city blocks.^21^ Traffic-related pollution and other built-environment stressors are also often concentrated in densely developed areas.^22^ Where building coverage is high, additional vegetation could therefore offset exposures that would otherwise be elevated. In low-density or sprawling areas, by contrast, greenness may accompany automobile dependence, lower physical activity, or structural disinvestment rather than relief from built hazards.^23^ Because the mix of vegetation and buildings differs from tract to tract, a model that assigns vegetation a single association may average over these contexts. Previous studies suggest that greenspace associations vary with urbanicity, community context, and greenspace configuration.^24–27^ A recent cohort study in China found stronger inverse associations of green space with cardiovascular mortality where impervious cover and population density were higher.^28^ Few studies, however, have tested whether building coverage modifies the association between vegetation and cardiometabolic disease within cities using an explicit interaction term.

High-resolution satellite imagery records the physical landscape continuously and at fine spatial scale.^29,30^ Deep learning models applied to satellite and street-level imagery can predict neighborhood health outcomes.^31–34^ Our previous analysis of the imagery used here found that convolutional neural network (CNN) features predicted tract-level cardiometabolic disease prevalence across these cities.^32^ These features, however, are high-dimensional embeddings that cannot be decomposed into specific physical elements such as buildings, roads, or vegetation patches, so they cannot identify design targets or test interactions between elements. Zero-shot semantic segmentation models, including the Segment Anything Model 3 (SAM3), can instead extract named, pixel-level coverage of each element from high-resolution imagery, which allows transparent regression modeling.

In this study, we examined the associations of vegetation and building coverage with cardiometabolic disease prevalence across urban neighborhoods, focusing on whether building coverage modifies the association between vegetation and disease. We hypothesized that vegetation would be more strongly associated with lower disease prevalence in areas with greater building coverage. We also evaluated whether vegetation coverage provides information beyond conventional NDVI measures.

## Methods

### Study Design

We conducted a cross-sectional, ecological study of census tracts in seven U.S. cities: Bellevue, Washington; Brownsville, Texas; Cleveland, Ohio; Denver, Colorado; Detroit, Michigan; Fremont, California; and Kansas City, Missouri. These cities were included in our previous deep learning analysis of satellite imagery and cardiometabolic disease,^32^ and they differ in climate, urban form, and demographic composition. The unit of analysis was the census tract.

### Data Sources

#### Satellite imagery

We used the 31,723 Google Maps satellite image tiles assembled for our previous analysis of these cities.^32^ Each tile is 640 × 640 pixels at zoom level 18, which gives submeter resolution, and reflects ground conditions in approximately 2019 to 2020. Tiles were centered on the points of a regular 280-m grid laid over each census tract. Each tile was assigned to the tract containing its center and was not clipped at the tract boundary, so tiles near a boundary include some adjacent land.

#### Health outcomes

Tract-level prevalence of CHD, stroke, and CKD among adults aged 18 years or older came from the 2021 release of CDC PLACES. PLACES does not measure disease directly in each tract. Instead, it estimates tract prevalence by multilevel regression and poststratification, combining responses to the Behavioral Risk Factor Surveillance System (BRFSS) survey with American Community Survey population data.^35^ The 2021 release is based on 2019 BRFSS data.

#### Socioeconomic covariates

We obtained nine tract-level covariates from the American Community Survey (ACS) 2014–2018 5-year estimates: median household income, median age, total population, percent of residents below the poverty line (among those for whom poverty status is determined), percent of adults aged 25 years or older without a high school diploma, percent male, percent non-Hispanic Black, percent Hispanic, and percent of housing units occupied by renters.

#### Race and ethnicity

We used ACS tract-level estimates for percent non-Hispanic Black and percent Hispanic, based on self-reported race and Hispanic origin. They were included as covariates because tract racial and ethnic composition is associated with both cardiometabolic disease prevalence and the built environment through structural factors such as residential segregation and disinvestment, not as biological variables.

### Measuring Vegetation, Buildings, and Roads

We segmented each tile with SAM3,^36,37^ a model that outlines objects in an image from short text descriptions without being trained for the specific task (zero-shot segmentation). We ran SAM3 through the open-source segment-geospatial Python package. For each class, we combined the masks from several related text prompts (for example, “tree” and “foliage mass” for vegetation; Text S1). We then calculated the percentage of each tile assigned to each class and averaged these percentages across the tiles in each tract (median, 17 tiles) to obtain tract-level vegetation, building, and road coverage (Figure 1).

**Figure 1.**
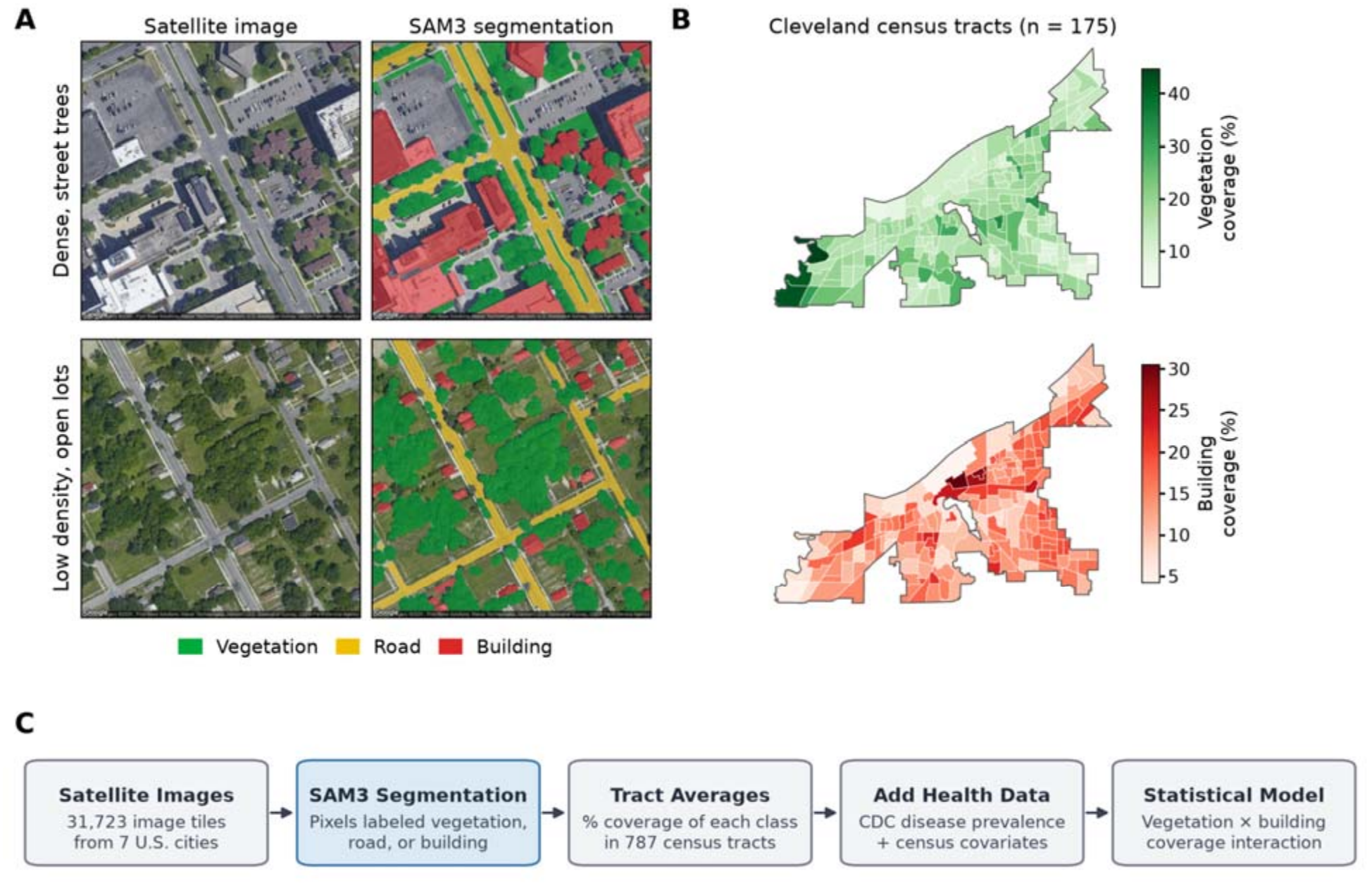
Measuring vegetation, road, and building coverage from satellite imagery. (A) Example tiles from a densely built block with street trees (top) and a low-density block with open lots (bottom) in Detroit, shown as the satellite image and the SAM3 segmentation. (B) Tract-level vegetation (top) and building (bottom) coverage for the 175 Cleveland census tracts in the study sample. (C) Analysis pipeline. Satellite imagery in panel A: Imagery ©2020 Google, First Base Solutions, Maxar Technologies, Sanborn, U.S. Geological Survey, USDA Farm Service Agency.

### Segmentation Validation

To assess accuracy, one author hand-corrected the SAM3 masks for 50 tiles, randomly sampled within cities in proportion to each city’s number of tiles, to create reference masks (Text S1). Vegetation was defined as any visibly green vegetation, including tree canopy and green lawns. For each class, we summarized agreement as pooled intersection-over-union (1 indicates perfect agreement) and as the absolute difference in coverage percentage.

### Analytic Sample

We linked the imagery-derived measures, PLACES outcomes, and ACS covariates by 2010 census tract identifier. After two tracts with missing outcome or covariate data were excluded, the analytic sample included 787 tracts.

### Statistical Analysis

#### Outcomes and predictors

Prevalence estimates were right-skewed, so we modeled the natural logarithm of each outcome. A regression coefficient b therefore corresponds to an approximate 100 × [exp(b) − 1]% difference in prevalence. We standardized all built-environment and socioeconomic predictors to a mean of 0 and an SD of 1, so each coefficient describes the difference associated with a 1-SD higher value of the predictor.

#### Model sequence

We fitted five linear regression models for each outcome. M1 included only the three built-environment measures, M2 only the nine socioeconomic covariates, and M3 both. M4, our primary model, added city fixed effects to M3, so that associations were estimated from differences between tracts within the same city; its standard errors were clustered by city. M5 replaced the city fixed effects with a random intercept for city and served as a sensitivity analysis. M1 to M3 were fitted by ordinary least squares and M5 by restricted maximum likelihood. We compared model fit using R², adjusted R², the Akaike information criterion (AIC), and the Bayesian information criterion (BIC).

#### Contribution of the built environment

To estimate how much the three built-environment measures explained beyond socioeconomic composition, we compared nested models with F-tests, first without city effects (M3 vs. M2) and then with city fixed effects.

#### Effect modification by building coverage

Our primary analysis tested whether the association between vegetation and disease prevalence differed by building coverage. We added a vegetation × building coverage product term to M4, which also included road coverage, the nine socioeconomic covariates, and city fixed effects. To show the size of the association at contrasting levels of development, we estimated the vegetation association (its marginal effect) at the 10th and 90th percentiles of building coverage. Because building coverage is correlated with neighborhood socioeconomic status, we also fitted an analogous model with a vegetation × median household income interaction. If the building interaction simply reflected income, a similar income interaction would be expected. We tested the income interaction with a likelihood-ratio test against the model without it.

#### Inference with few cities

Standard errors clustered by city can be unreliable when there are few clusters, as here with seven cities.^38^ We therefore calculated p-values for the vegetation × building coverage interaction with a wild cluster bootstrap. This procedure fits the model without the interaction, randomly reweights each city’s residuals to create new datasets under the null hypothesis, and refits the full model to each dataset. With seven cities and a six-point weight distribution,^39^ all 279,936 possible weightings could be enumerated exactly rather than sampled. The two-sided p-value was the proportion of bootstrap t-statistics at least as large in absolute value as the observed t-statistic. P-values for main effects and block F-tests rely on conventional cluster-robust standard errors and should be interpreted with this limitation in mind.

#### Sensitivity analyses

We assessed the robustness of the primary interaction in several ways. First, because census tracts vary widely in land area, we added log tract land area as a covariate. Second, we refitted the model seven times, each time omitting one city, to check that no single city drove the result; for each of these six-city models, all 46,656 bootstrap weightings were enumerated. Third, because tract averages include tiles with no buildings or roads, we restricted the exposures to tiles containing buildings or roads. Fourth, we refitted the models without percent non-Hispanic Black to check that collinearity among the socioeconomic covariates did not affect the results; all variance inflation factors were below 5.2, and the highest were for percent Hispanic (5.15) and percent non-Hispanic Black (5.09) (Table S4).

Because neighboring tracts may resemble each other, we tested the model residuals for spatial autocorrelation with Moran’s I,^40^ comparing each tract with its eight nearest neighbors. We also refitted the interaction model with Conley standard errors, which allow for spatial correlation,^41^ at distance cutoffs of 5, 10, 25, and 50 km (Table S7). To check consistency across data releases, we refitted the primary model with outcomes from the PLACES 2022 release for the same 787 tracts (Table S8). To compare segmented vegetation with a conventional greenness index, we correlated it with tract-mean NDVI from the Moderate Resolution Imaging Spectroradiometer (MODIS MOD13Q1 product; 250-m resolution; 2019 annual average). We then refitted the primary interaction model with NDVI in place of segmented vegetation, with both measures standardized, using the 713 tracts with NDVI data (Table S10). Finally, because the same interaction was tested for three highly correlated outcomes (r = 0.96 to 0.99), we adjusted the bootstrap p-values with the Benjamini-Hochberg false discovery rate procedure.^42^

Segmentation was run with segment-geospatial (version 1.2) and PyTorch (version 2.7) on an NVIDIA graphics processing unit. Statistical analyses were performed in Python 3.11 with statsmodels (version 0.14) for the regression models, the PySAL esda package (version 2.6) for Moran’s I, and custom code for the wild cluster bootstrap and Conley standard errors, together with SciPy, NumPy, and pandas. All tests were two-sided, with p < 0.05 considered statistically significant. We followed the STROBE reporting guideline for cross-sectional studies (Supporting Information).

### Ethics

This study used publicly available, aggregate, de-identified data and did not involve human participants; it was therefore not subject to institutional review board review.

## Results

### Study Sample

The final analytic sample included 787 census tracts across seven cities, with tract counts ranging from 28 in Bellevue to 291 in Detroit (37.0% of the sample). Socioeconomic and built-environment characteristics varied across cities (Table 1), and disease prevalence was lower in higher-income cities. Fremont and Bellevue, the highest-income cities (approximately $119,000 to $134,000), exhibited the lowest CHD prevalence rates (3.4% and 4.0%, similar to Denver at 4.0%). In contrast, Cleveland and Detroit, the lowest-income cities (approximately $29,000), exhibited the highest rates (8.6% and 8.3%). The overall mean prevalence was 7.0% for CHD, 4.9% for stroke, and 4.1% for CKD.

**Table 1.** Baseline characteristics of the study population by city. Values are median (IQR) for median household income, total population, all percentage socioeconomic variables, and vegetation coverage, and mean ± SD for disease prevalence, median age, road coverage, and building coverage. N (census tracts) is a count.

| **Variable** | **Overall** | **Bellevue** | **Brownsville** | **Cleveland** | **Denver** | **Detroit** | **Fremont** | **Kansas City** |
|---|---|---|---|---|---|---|---|---|
| N (census tracts) | 787 | 28 | 48 | 175 | 143 | 291 | 43 | 59 |
| **Health Outcomes** |  |  |  |  |  |  |  |  |
| CHD Prevalence (%) | 7.0 ± 2.7 | 4.0 ± 0.6 | 7.3 ± 2.0 | 8.6 ± 2.4 | 4.0 ± 1.2 | 8.3 ± 2.0 | 3.4 ± 0.7 | 6.9 ± 1.9 |
| Stroke Prevalence (%) | 4.9 ± 2.4 | 2.2 ± 0.3 | 4.1 ± 1.1 | 6.1 ± 2.3 | 2.4 ± 0.8 | 6.3 ± 1.7 | 2.0 ± 0.4 | 4.5 ± 1.7 |
| CKD Prevalence (%) | 4.1 ± 1.6 | 2.1 ± 0.3 | 4.4 ± 1.0 | 4.7 ± 1.4 | 2.4 ± 0.6 | 5.0 ± 1.1 | 2.0 ± 0.3 | 3.7 ± 1.2 |
| **Socioeconomic Variables** |  |  |  |  |  |  |  |  |
| Median Household Income (\$) | 33,622 (24,556–56,228) | 118,742 (100,378–141,325) | 32,171 (25,162–38,231) | 26,875 (21,736–33,852) | 63,640 (49,024–82,546) | 26,981 (22,128–33,956) | 129,142 (108,242–156,567) | 37,264 (33,396–52,242) |
| Below Poverty Line (%) | 29.8 (14.0–41.4) | 5.8 (4.2–8.5) | 35.6 (28.6–43.8) | 36.4 (28.0–44.2) | 12.0 (6.9–19.1) | 37.5 (29.3–46.9) | 3.7 (2.3–6.3) | 22.8 (11.1–32.3) |
| Less than High School (%)[1] | 18.0 (9.9–26.4) | 3.6 (2.2–5.7) | 44.5 (30.6–52.7) | 21.3 (15.9–27.4) | 8.0 (2.9–23.2) | 19.0 (13.4–25.0) | 6.0 (4.1–8.6) | 22.0 (14.1–31.4) |
| Median Age (years) | 36.2 ± 7.1 | 39.4 ± 4.3 | 31.0 ± 5.3 | 37.5 ± 7.9 | 35.3 ± 6.2 | 36.4 ± 7.4 | 39.1 ± 4.8 | 34.4 ± 5.7 |
| Non-Hispanic Black (%) | 33.2 (4.4–91.5) | 1.8 (0.9–3.7) | 0.0 (0.0–0.2) | 62.8 (18.0–93.2) | 4.4 (1.7–12.4) | 91.5 (79.2–95.5) | 2.3 (1.3–4.4) | 20.5 (9.8–41.2) |
| Hispanic (%) | 6.3 (0.7–24.1) | 5.6 (3.6–7.8) | 95.0 (92.2–98.0) | 3.4 (0.6–17.2) | 20.4 (10.2–46.5) | 0.7 (0.0–2.8) | 11.8 (5.6–18.2) | 25.1 (15.5–44.5) |
| Male (%) | 48.7 (45.8–51.3) | 50.2 (48.2–51.7) | 48.8 (46.4–50.1) | 48.2 (45.0–51.3) | 50.1 (48.0–52.3) | 47.5 (44.5–50.6) | 49.6 (47.8–51.3) | 49.6 (46.8–52.9) |
| Renter-Occupied Housing (%) | 49.1 (37.0–64.1) | 31.0 (20.4–58.0) | 36.0 (26.4–49.6) | 59.9 (48.8–70.2) | 47.7 (31.3–66.2) | 49.5 (41.1–61.8) | 32.2 (19.0–45.5) | 42.4 (31.8–55.6) |
| Total Population (n) | 2,813 (1,772–4,198) | 5,573 (4,225–6,756) | 4,198 (2,744–5,161) | 2,100 (1,398–2,777) | 4,596 (3,494–5,692) | 2,165 (1,511–3,107) | 5,148 (4,221–6,790) | 2,479 (1,628–3,289) |
| **Built Environment (SAM3 Features)** |  |  |  |  |  |  |  |  |
| Vegetation Coverage (%) | 10.8 (6.3–16.6) | 17.2 (11.4–29.9) | 9.0 (6.4–14.5) | 17.0 (13.9–20.1) | 8.9 (6.4–10.5) | 7.1 (3.0–13.5) | 6.9 (5.8–8.4) | 20.4 (15.5–26.4) |
| Road Coverage (%) | 9.9 ± 2.9 | 7.1 ± 2.3 | 8.1 ± 3.0 | 9.3 ± 2.7 | 9.4 ± 2.8 | 11.3 ± 2.4 | 10.4 ± 3.5 | 8.1 ± 2.8 |
| Building Coverage (%) | 13.5 ± 5.4 | 13.3 ± 7.3 | 10.7 ± 5.4 | 14.8 ± 4.6 | 16.5 ± 4.8 | 12.0 ± 3.7 | 19.3 ± 7.5 | 7.6 ± 4.1 |

*[1] Percent of adults aged 25 years or older without a high school diploma.*

### Feature Validation

In the 50-tile random validation sample, pooled intersection-over-union was 0.99 for buildings (95% CI, 0.98–1.00), 0.90 for roads (0.86–0.94), and 0.85 for vegetation (0.74–0.91), with a mean absolute coverage error of 1.1 percentage points. SAM3 coverage was highly correlated with reference coverage for all classes (r ≥ 0.98), and errors were almost exclusively omissions: SAM3 underestimated vegetation by a mean of 2.4 percentage points and roads by 0.7. SAM3 detected no vegetation on 5 of 39 tiles containing reference vegetation, which together accounted for 3.4% of reference vegetation area. Per-class accuracy metrics are provided in Table S6. Figure S1 shows four validation tiles with their manual and SAM3 masks and the pixels on which the two disagree.

### Model Performance

Environmental features alone accounted for 15 to 16% of the tract-level variance in log-transformed disease prevalence across all three outcomes (M1 R² = 0.147 to 0.163). Socioeconomic status (SES) predictors explained a greater proportion of variance (M2 R² = 0.811 to 0.891). Incorporating environmental predictors with SES improved model fit for all three outcomes: CHD R² = 0.817, stroke R² = 0.896, and CKD R² = 0.888 (M3). Including city fixed effects further improved model fit (M4 R² = 0.844 to 0.907 across outcomes). Table 2 presents complete model performance metrics. The city random-intercept model (M5) converged for all three outcomes and produced an interaction estimate comparable to that from M4 (CHD b = −0.0222, p = 0.004). With only seven clusters, however, the random-effects variance is imprecisely estimated, so we retained the fixed-effects specification throughout.

**Table 2.**
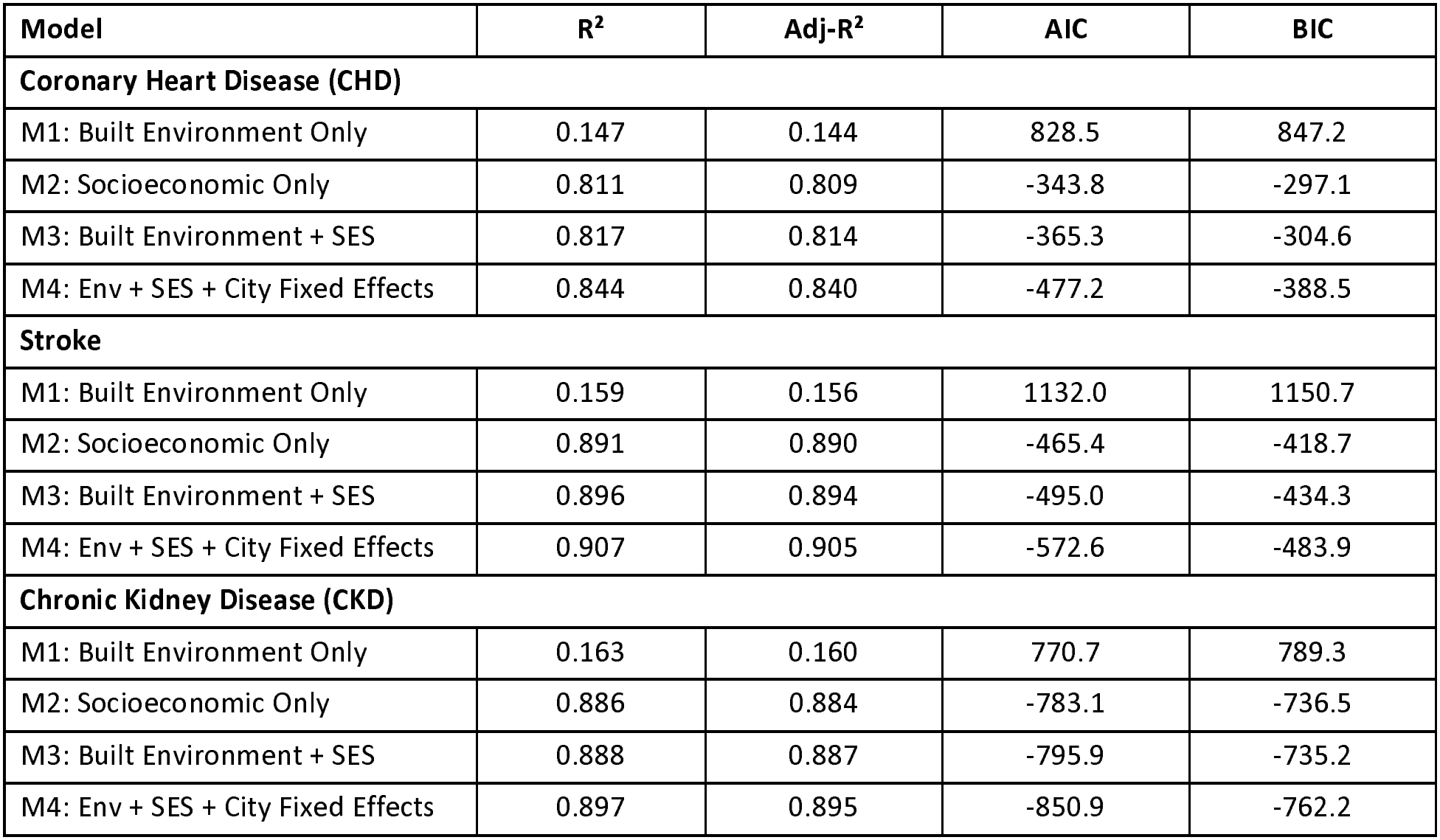
Model fit statistics by model tier and outcome. City fixed effects (M4) are the primary specification for all three outcomes.

### Environmental Block F-tests

The three environmental predictors added significantly over SES alone for all three outcomes (CHD: F(3, 774) = 9.17, p < 0.001; Stroke: F(3, 774) = 11.92, p < 0.001; CKD: F(3, 774) = 6.23, p < 0.001). The within-city environmental contribution, after accounting for city fixed effects, was smaller: it was significant for CKD (F(3, 768) = 2.80, p = 0.039) and non-significant for stroke (F(3, 768) = 2.23, p = 0.083) and CHD (F(3, 768) = 1.31, p = 0.27).

### Environmental Feature Coefficients

All coefficients are reported per one standard deviation increase in the z-scored predictor. After adjusting for city effects, road coverage was significantly associated with stroke (b = 0.017, SE = 0.008, p = 0.027) and CKD (b = 0.016, SE = 0.007, p = 0.021). Building coverage was not significantly associated with any outcome (p = 0.34 to 0.90). Exclusion of the non-Hispanic Black percentage did not change the direction of the primary interaction or its statistical significance for CHD and stroke (for CKD, p = 0.051), although the road-coverage coefficients approximately doubled in magnitude, indicating sensitivity to covariate specification (Table S5).

Vegetation was positively associated with all three outcomes in the pooled model (CHD M3: b = 0.037, p < 0.001; stroke: b = 0.041, p < 0.001; CKD: b = 0.024, p < 0.001), but this association attenuated toward zero after adjusting for city effects. In the primary within-city specification, vegetation had no significant main effect for any outcome (CHD p = 0.95; stroke p = 0.31; CKD p = 0.19). As described below, the within-city vegetation association varied with building coverage. Table 3 reports all coefficients from the primary specification.

**Table 3.** Environmental and socioeconomic coefficients in the primary within-city specification (city fixed effects, M4, for all three outcomes). Values are β (cluster-robust SE); p-values follow. The vegetation × building-coverage interaction is tested separately using a wild-cluster bootstrap (Table S1). * p < 0.05; † p < 0.10.

| **Variable** | **CHD β (SE)** | **CHD p** | **Stroke β (SE)** | **Stroke p** | **CKD β (SE)** | **CKD p** |
|---|---|---|---|---|---|---|
| **Built Environment (SAM3 Features)** |  |  |  |  |  |  |
| Vegetation Coverage | -0.000 (0.006) | 0.946 | +0.008 (0.007) | 0.312 | +0.007 (0.005) | 0.190 |
| Road Coverage | +0.014 (0.008) | 0.089 † | +0.017 (0.008) | 0.027 * | +0.016 (0.007) | 0.021 * |
| Building Coverage | +0.001 (0.008) | 0.905 | +0.003 (0.005) | 0.536 | +0.003 (0.004) | 0.341 |
| **Socioeconomic Variables** |  |  |  |  |  |  |
| Median Household Income | -0.139 (0.024) | <0.001 * | -0.129 (0.021) | <0.001 * | -0.091 (0.017) | <0.001 * |
| Median Age | +0.135 (0.029) | <0.001 * | +0.120 (0.025) | <0.001 * | +0.104 (0.020) | <0.001 * |
| Total Population | -0.015 (0.013) | 0.264 | -0.009 (0.013) | 0.486 | -0.011 (0.011) | 0.325 |
| Below Poverty Line | +0.154 (0.028) | <0.001 * | +0.148 (0.024) | <0.001 * | +0.140 (0.021) | <0.001 * |
| Less than High School | +0.086 (0.014) | <0.001 * | +0.094 (0.015) | <0.001 * | +0.064 (0.013) | <0.001 * |
| Male | -0.022 (0.006) | <0.001 * | -0.022 (0.007) | 0.002 * | -0.021 (0.005) | <0.001 * |
| Non-Hispanic Black | +0.054 (0.015) | <0.001 * | +0.261 (0.013) | <0.001 * | +0.201 (0.010) | <0.001 * |
| Hispanic | -0.017 (0.012) | 0.172 | -0.001 (0.014) | 0.914 | +0.049 (0.011) | <0.001 * |
| Renter-Occupied Housing | -0.071 (0.010) | <0.001 * | -0.066 (0.012) | <0.001 * | -0.046 (0.008) | <0.001 * |

### Vegetation × Building Coverage Interaction

The vegetation × building coverage interaction was negative for all three outcomes (Table S1). For CHD, the interaction term was b = −0.0232 (SE = 0.007, asymptotic p < 0.001, wild cluster bootstrap p = 0.014). For stroke, b = −0.0163 (SE = 0.006, asymptotic p = 0.004, bootstrap p = 0.018). For CKD, b = −0.0112 (SE = 0.005, asymptotic p = 0.020, bootstrap p = 0.014). The interaction was statistically significant for all three outcomes, and the CKD result was consistent with the CHD and stroke findings. After Benjamini-Hochberg adjustment, the interaction remained significant for all three outcomes (q = 0.018 for each). The CKD interaction was, however, more sensitive to model specification than the CHD interaction: it was not significant with a city random intercept (M5; p = 0.068) or after excluding percent non-Hispanic Black (p = 0.051; Table S5), whereas the CHD interaction remained significant in every specification examined.

Residuals showed statistically significant positive spatial autocorrelation (Moran’s I = 0.123 for CHD, 0.131 for stroke, and 0.114 for CKD; all p = 0.001). The interaction remained significant for all three outcomes under Conley spatial HAC standard errors at every distance cutoff examined (CHD p ≤ 0.001; stroke p ≤ 0.017; CKD p ≤ 0.049; Table S7). Refitting the primary model with CDC PLACES 2022 outcomes reproduced the interaction for all three outcomes (CHD b = −0.0234, bootstrap p = 0.014; stroke b = −0.0166, bootstrap p = 0.016; CKD b = −0.0139, bootstrap p = 0.013) (Table S8).

The vegetation slope declined as building coverage increased. At the 10th percentile of building coverage, a one standard deviation increase in vegetation was associated with a +0.008 log-unit change in CHD prevalence (95% CI, −0.008 to +0.024). At the 90th percentile, it was associated with a −0.047 log-unit change, approximately 5% lower prevalence (95% CI, −0.082 to −0.012). The difference between these slopes was −0.055 (95% CI, −0.088 to −0.023). The same ordering held for all three outcomes (Figure 2, Table S1). The joint distribution of vegetation and building coverage is shown by city in Figure S2.

**Figure 2.**
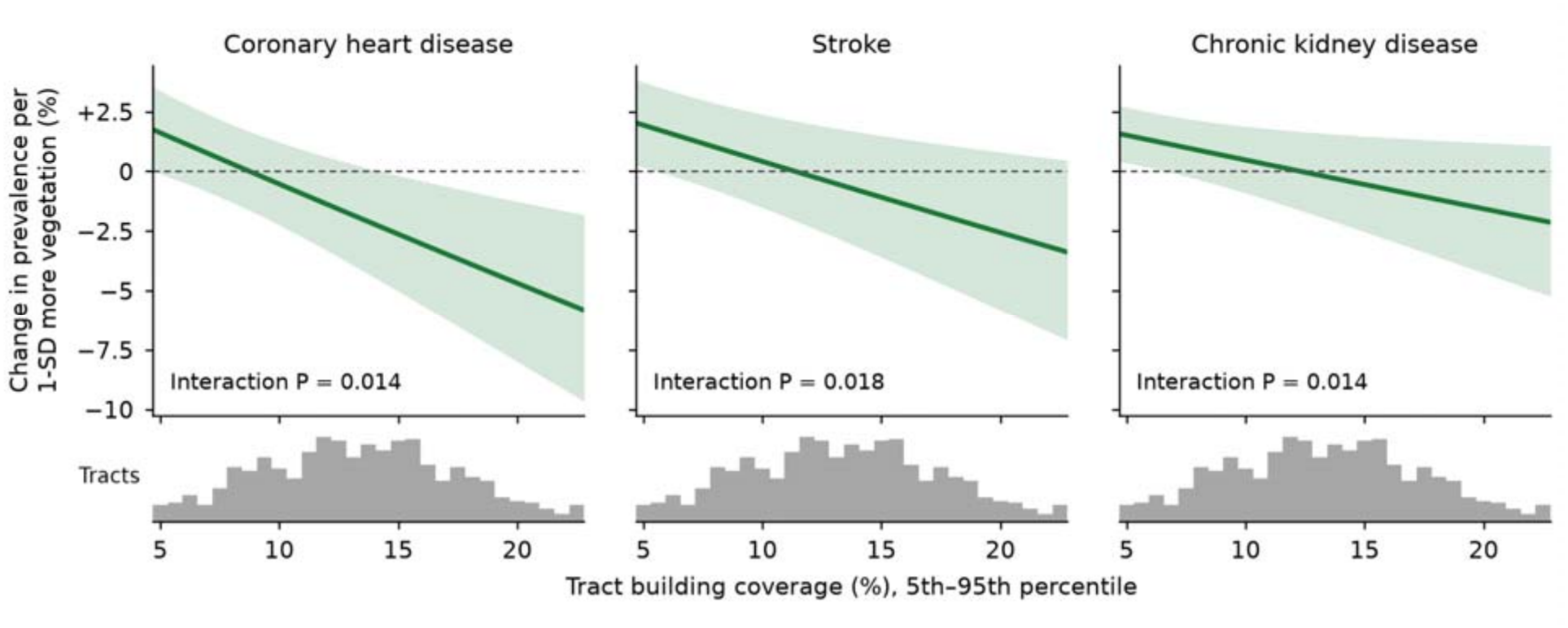
Association of vegetation with cardiometabolic disease prevalence across building coverage. Lines show the estimated percent change in tract prevalence per 1-SD increase in vegetation coverage as a function of tract building coverage (5th to 95th percentile), from the city fixed-effects model with a vegetation × building coverage interaction (N = 787). Shaded bands are 95% confidence intervals from cluster-robust standard errors; P values are wild cluster bootstrap P values for the interaction term. Histograms show the distribution of tract building coverage.

To determine whether this moderation was attributable to physical building coverage rather than correlated socioeconomic composition, we tested a parallel vegetation × median-income interaction. It was non-significant for all outcomes (CHD p = 0.70, stroke p = 0.42, CKD p = 0.40; likelihood-ratio tests p ≥ 0.55; Table S2). Adjusting for log tract land area left the interaction unchanged (CHD b = −0.0234, p < 0.001; stroke b = −0.0165, p = 0.003; CKD b = −0.0114, p = 0.016). Restricting the exposures to tiles containing buildings or roads left the interaction significant for all three outcomes (CHD b = −0.0225, bootstrap p = 0.019; stroke b = −0.0156, p = 0.029; CKD b = −0.0103, p = 0.031; Table S9). Tract NDVI was weakly correlated with SAM3 vegetation coverage (r = 0.25; within cities, r = 0.02; Figure 3A). Substituting NDVI produced no evidence of modification by building coverage for any outcome (bootstrap p = 0.50 to 0.75; Figure 3B). In the same 713 tracts, SAM3 vegetation reproduced the interaction for all three outcomes (CHD b = −0.023, bootstrap p = 0.013; stroke b = −0.016, p = 0.017; CKD b = −0.011, p = 0.011; Table S10; Figure 3B). In a leave-one-city-out analysis, the interaction coefficient was negative for all three outcomes in each exclusion. It remained statistically significant in all seven exclusions for all three outcomes (Table S3; Figure S3).

**Figure 3.**
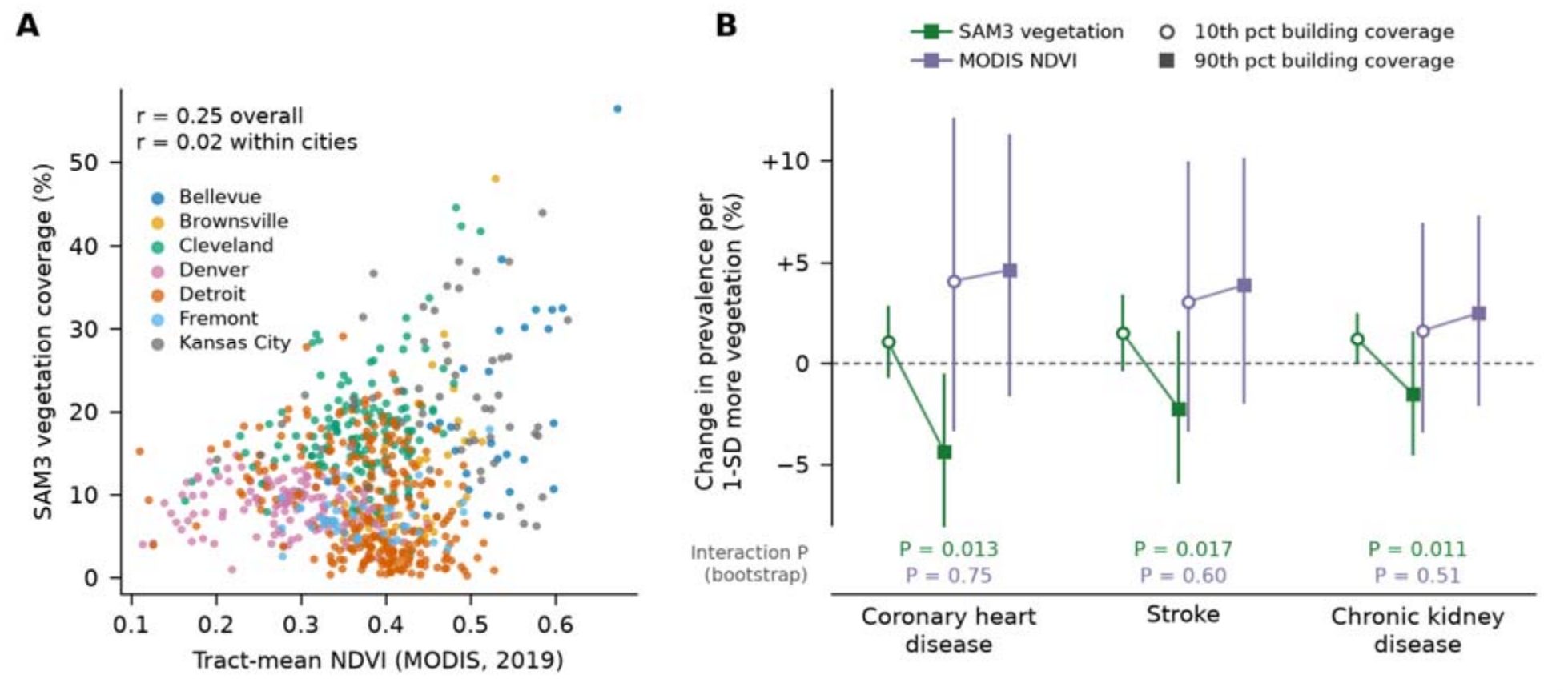
Segmented vegetation compared with NDVI in the 713 tracts with an available NDVI value. (A) SAM3 vegetation coverage versus tract-mean MODIS NDVI (2019 annual average); each point is a census tract, colored by city. (B) Percent change in prevalence per 1-SD increase in SAM3 vegetation (green) or NDVI (purple) at the 10th (open circles) and 90th (filled squares) percentiles of building coverage, from city fixed-effects models with a vegetation × building coverage interaction. Lines connect the two estimates for each exposure; a downward line indicates a more negative vegetation association where building coverage is higher. Vertical bars are 95% confidence intervals from cluster-robust standard errors. P values below each outcome are wild cluster bootstrap P values for the interaction term (Table S10).

## Discussion

In this cross-sectional study of 787 census tracts in seven U.S. cities, the association between vegetation segmented from high-resolution satellite imagery and cardiometabolic disease prevalence depended on surrounding building coverage. For CHD, greater vegetation was associated with lower prevalence where building coverage was high and showed little association where it was low. The interaction was also significant for stroke and CKD, consistent with the CHD finding, although for these two outcomes the vegetation association at high building coverage was not individually significant, and the CKD interaction was more sensitive to model specification. Tract-mean NDVI was only weakly correlated with segmented vegetation and showed no comparable interaction. In pooled models, vegetation was positively associated with prevalence, but this association disappeared after accounting for city, and socioeconomic covariates explained most of the tract-level variation in prevalence.

The two vegetation measures shared little information. Tract-mean NDVI was weakly correlated with segmented vegetation overall (r = 0.25) and essentially uncorrelated with it within cities (r = 0.02), and only segmented vegetation showed modification by building coverage (Table S10; Figure 3). NDVI estimates were slightly positive at both low and high building coverage, and none differed from zero (Figure 3B). Several features of the two measures could explain this divergence. Segmentation counts visible vegetation in imagery with submeter resolution, whereas a MODIS pixel, at least 250 m across, averages vegetation with roofs and pavement in built-up tracts, so small patches of street trees and yards are diluted.^16^ NDVI also integrates all photosynthetic biomass, including lawns, vacant lots, and seasonal vegetation, and the annual average used here combines leaf-on and leaf-off conditions. Street-view studies have reported a similar divergence. In those studies, associations with image-derived vegetation persisted after adjustment for NDVI, which the authors took to mean that the measures capture different aspects of greenspace.^19,43^ Because we used a coarse, annually averaged NDVI product, a higher-resolution growing-season index might agree more closely with segmented vegetation, and the comparison should be regarded as indicative. Even so, in densely built tracts, where mixed pixels are most common, the two measures should not be treated as interchangeable.

This contrast therefore reflects spatial resolution as well as method. Segmentation nonetheless offers practical advantages over high-resolution NDVI: it requires only true-color imagery, which is available far more widely than near-infrared data at submeter resolution, and it yields vegetation, building, and road coverage from the same image, which is what allowed their interaction to be tested.

Higher residential greenness has generally been associated with lower cardiovascular risk and lower prevalence of hypertension, dyslipidemia, and diabetes.^10–12^ Meta-analyses have reported pooled estimates of 0.84 for cardiovascular mortality and 0.72 for type 2 diabetes across 143 studies^44^ and a pooled OR of 0.90 per NDVI increment for metabolic syndrome.^15^ The positive pooled vegetation association observed here disappeared with city fixed effects, which suggests that it reflected differences between cities rather than a within-city relationship. Within cities, vegetation showed no association on average, which resembles the null NDVI association in a nationwide U.S. cohort^19^ and, in our data, may partly reflect associations that differ by building coverage.

Evidence specific to kidney disease is more limited. In a longitudinal cohort of 1.46 million Medicare beneficiaries, greenness was associated with lower kidney-disease hospitalization overall but not with chronic kidney disease specifically.^45^ In a clinical cohort of 64,565 patients with chronic kidney disease, higher greenness was associated with lower mortality and slower progression to end-stage disease.^46^ Consistent with this more limited evidence, the CKD interaction in our data agreed with the CHD and stroke findings but was more sensitive to model specification.

The central finding of this study is effect modification by building coverage. A systematic review reported that protective associations of greenspace with cardiovascular outcomes were generally stronger in more urban environments.^24^ U.S. research has also examined how associations between greenspace and cardiovascular outcomes differ across levels of urbanicity.^20^ In China, inverse associations of green space with cardiovascular mortality were stronger where impervious cover and population density were higher.^28^ In a U.S. Medicare cohort, inverse associations of street-view trees and other green cover with Parkinson’s disease hospitalization were stronger in more densely populated areas.^43^ Our results extend this pattern to tracts within cities and to a directly measured feature of urban form, with the most negative vegetation association where building coverage was highest. Unlike earlier deep learning analyses of the same cities, which predicted tract prevalence from image embeddings,^32,34^ the segmentation approach used here identifies which physical elements are associated with prevalence and how they interact.

Road coverage was associated with higher stroke and chronic kidney disease prevalence after adjustment for socioeconomic status and city, directionally consistent with literature linking near-roadway air pollution and traffic noise to cardiovascular disease.^22,47–49^ These secondary associations were sensitive to covariate specification (Table S5) and were not evaluated with bootstrap inference, so they should be interpreted cautiously.

The vegetation × building-coverage interaction is consistent with the harm-reduction pathway, although we did not measure any mediator. In tracts with high building coverage (e.g., Figure 1A, top), where impervious surfaces, urban heat, and traffic-related pollution are concentrated, vegetation could plausibly act through temperature moderation,^18,21,50^ pollution interception,^51,52^ or greater opportunities for physical activity and stress recovery.^10,22^ Where these stressors are less concentrated, the same pathways would be expected to yield less benefit. Building coverage may also mark correlated features that we did not measure, such as street connectivity, land-use mix, or access to services. The interaction is therefore better interpreted as context dependence than as evidence for a specific mechanism.

At low building coverage, the vegetation association was slightly positive for all three outcomes, although none of these estimates was individually significant. In low-density tracts, greenness may partly reflect vacant or overgrown lots (e.g., Figure 1A, bottom), particularly in cities with extensive demolition such as Detroit and Cleveland, or automobile-dependent development.^23^ In these settings, vegetation may mark disinvestment rather than an amenity. Unmeasured differences in land use could also contribute. This pattern should not be read as evidence that vegetation is harmful in less built-up areas.

### Strengths and limitations

This study has several strengths. Segmentation produced separate, named measures of vegetation, building, and road coverage from the same imagery, which allowed their joint and interacting associations to be modeled directly and made the exposure definitions transparent. The analysis covered census tracts in seven geographically and demographically diverse cities. It addressed the small number of city clusters with an exhaustive wild cluster bootstrap and leave-one-city-out analyses and assessed robustness to spatial dependence, outcome data release, and exposure definition. The NDVI comparison provided a direct test of whether a conventional greenness index captured the same pattern.

This study also has limitations. First, the design was cross-sectional and ecological, and the outcomes were model-based estimates, so the associations apply to tracts rather than individuals and do not establish causality. Because PLACES estimates partly reflect demographic composition, within-city differences may also reflect demographic structure not captured by our covariates, and the PLACES 2022 replication is not independent confirmation. Second, exposure was measured with error. Overhead imagery cannot capture vertical building density or three-dimensional vegetation, canopy overhanging roofs and streets may hide built surfaces, the prompts may weight tree canopy more than grass, and image capture dates were unknown. SAM3 underestimated vegetation by 2.4 percentage points on average, and agreement may be overstated because a single author produced the reference masks by correcting SAM3 output. If these errors are unrelated to disease prevalence, they would tend to bias associations toward the null. Third, we did not measure air pollution, diet, physical activity, or healthcare access, so residual confounding is possible, although the absence of modification by income argues against a purely socioeconomic explanation. Finally, 59% of tracts were in Detroit and Cleveland. The interactions persisted when each city was omitted in turn, but whether they generalize to other cities and to suburban and rural settings requires confirmation.

### Conclusions

In seven U.S. cities, the association between vegetation segmented from satellite imagery and tract-level cardiometabolic disease prevalence varied with surrounding building coverage. Vegetation was inversely associated with CHD prevalence where building coverage was high and approximately unassociated where it was low. Segmented vegetation showed this pattern where tract-mean NDVI did not, suggesting that segmentation of high-resolution imagery adds information to conventional greenness indices. If confirmed in longitudinal and individual-level studies, these findings would suggest that greening in densely built neighborhoods deserves priority in efforts to reduce cardiometabolic disease. Future studies should test this hypothesis with higher-resolution, seasonally matched greenness indices, measures of vegetation type, and measured mediators such as heat and air pollution. Because zero-shot segmentation requires no training labels, the same approach can be applied to imagery from other cities to test these hypotheses.

## Supporting Information

Segmentation workflow, prompts, and validation procedure (Text S1); segmentation validation examples (Figure S1); joint distribution of vegetation and building coverage by city (Figure S2); leave-one-city-out interaction estimates (Figure S3); primary interaction estimates and marginal effects; vegetation × income interaction; leave-one-city-out analyses; variance inflation factors; collinearity sensitivity analysis; segmentation accuracy; Conley spatial standard errors; PLACES 2022 replication; restricted-exposure analysis; NDVI comparison (PDF). STROBE checklist for cross-sectional studies (PDF).

## Acknowledgments

We acknowledge the CDC PLACES project and the U.S. Census Bureau for publicly available data. During manuscript preparation, the authors used Claude (Anthropic) to assist with editing the text; the authors reviewed and edited all content and take full responsibility for it.

## Data availability

CDC PLACES and ACS data are publicly available. Satellite imagery was obtained through the Google Static Maps API and cannot be redistributed under its terms of service. The tract-level analytic dataset, including SAM3-derived features, and all analysis code are available on Zenodo (https://doi.org/10.5281/zenodo.24985403).

