## Supporting Information for "Vegetation, Building Coverage, and Cardiometabolic Disease: A Satellite Image Segmentation Study in Seven U.S. Cities"

### Text S1. Segmentation workflow, prompts, and validation procedure

**Software and model.** Images were segmented with segment-geospatial (samgeo), an open-source Python package that applies the Segment Anything family of models to geospatial imagery (Wu and Osco 2023; https://github.com/opengeos/segment-geospatial). We used its SAM3 interface with the Hugging Face Transformers backend and the publicly released SAM3 model weights (facebook/sam3). Unlike earlier Segment Anything models, which segment objects indicated by points or boxes, SAM3 accepts a short noun phrase as a text prompt and returns a separate mask, with a confidence score, for every object in the image that matches the phrase (Carion et al. 2025). Detections with a confidence score below 0.5 were discarded, and mask probabilities were converted to binary masks at a threshold of 0.5, the package defaults. The model was not fine-tuned.

**Processing.** Each 640 × 640-pixel tile was loaded as a true-color (red, green, blue) image and processed independently. For each text prompt, all object masks that SAM3 returned for the tile were merged into one binary mask. The masks from all prompts for the same class were then combined, so that a pixel was assigned to the class if any prompt identified it. We used eight prompts for vegetation (“tree,” “tree crown,” “individual tree,” “vegetation,” “dense green texture,” “foliage mass,” “vegetation patch,” and “leafy area”), three for roads (“road,” “street,” and “pavement”), and three for buildings (“building,” “roof,” and “house”). Several prompts were used per class because a single prompt tended to miss some instances, such as small or isolated trees. Coverage for each class was calculated as the percentage of the tile’s pixels assigned to that class. Classes were processed separately, so a pixel could be counted in more than one class (for example, a tree crown overhanging a roof), and the three percentages need not sum to 100%.

**Aggregation to census tracts.** Tile-level coverage was averaged across all tiles assigned to each tract to obtain tract-level vegetation, building, and road coverage. Tracts contained between 2 and 2,617 tiles (median, 17; mean, 40.3). The three tract-level measures were standardized (mean 0, standard deviation 1) before entering the regression models.

**Validation.** We randomly sampled 50 of the 31,723 tiles, with the number from each city proportional to its share of all tiles. One author reviewed the SAM3 masks for each sampled tile and corrected them by hand to create reference masks. Vegetation was defined as any visibly green vegetation, including tree canopy and green lawns; sparse or dry grass, such as in vacant lots, was generally not labeled by either SAM3 or the reference. For each class, pooled intersection-over-union was calculated across all 50 tiles as the number of pixels that both SAM3 and the reference assigned to the class divided by the number that either assigned to it; a value of 1 indicates perfect agreement. Because the regression models use coverage percentages, we also calculated the absolute difference in coverage between SAM3 and the reference masks. Results are shown in Table S6 and Figure S1.

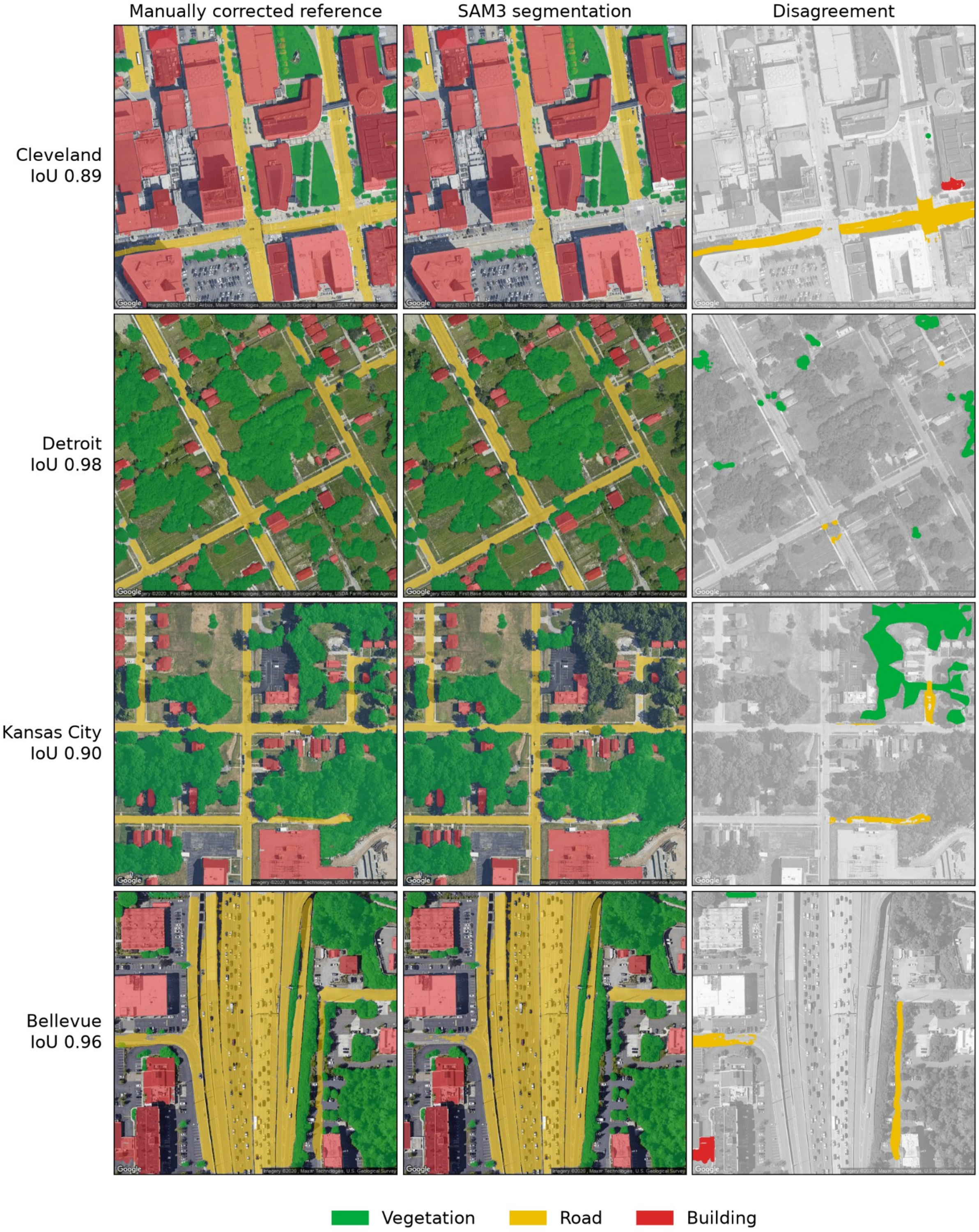

**Figure S1.** Manually corrected reference masks, SAM3 segmentation, and the pixels on which they disagree (colored by class) for four tiles from the 50-tile random validation sample. Tile-level IoU is shown for each tile; the median across all 50 tiles was 0.89 (per-class values in Table S6).

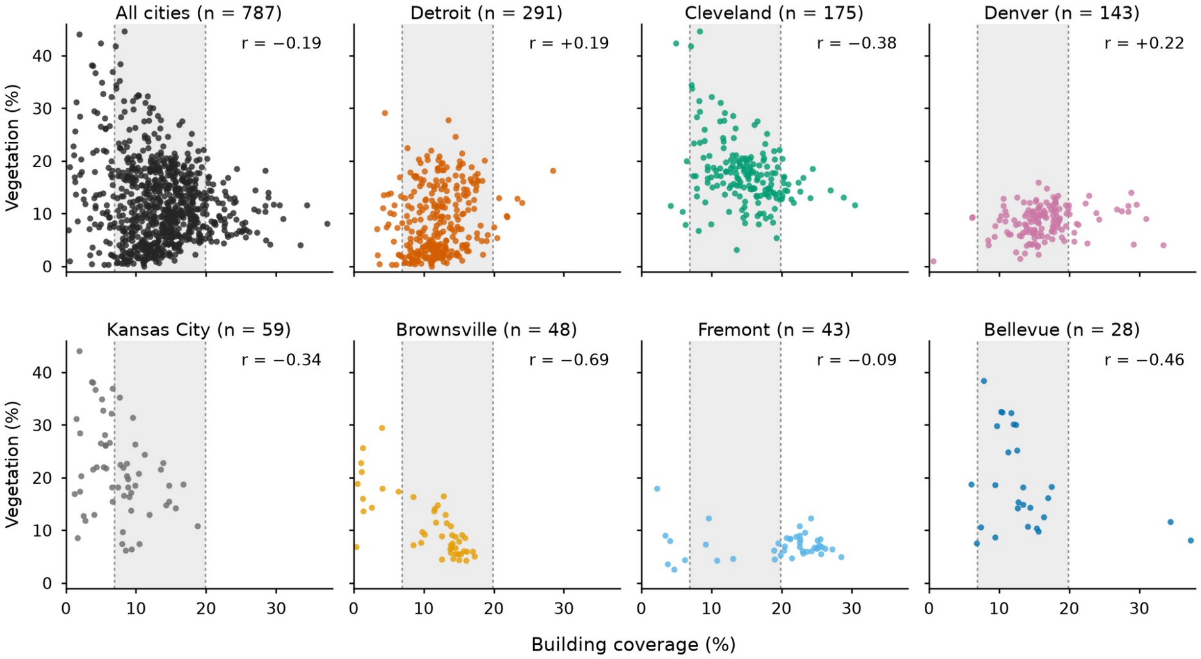

**Figure S2.** Vegetation coverage versus building coverage for all 787 census tracts and by city. Each point is a tract. The shaded band spans the 10th to 90th percentile of building coverage in the full sample (6.9% to 19.9%), the levels at which the vegetation association is reported; r is the Pearson correlation. Vegetation and building coverage were weakly inversely related overall ($r = -0.19$), with variation across cities.

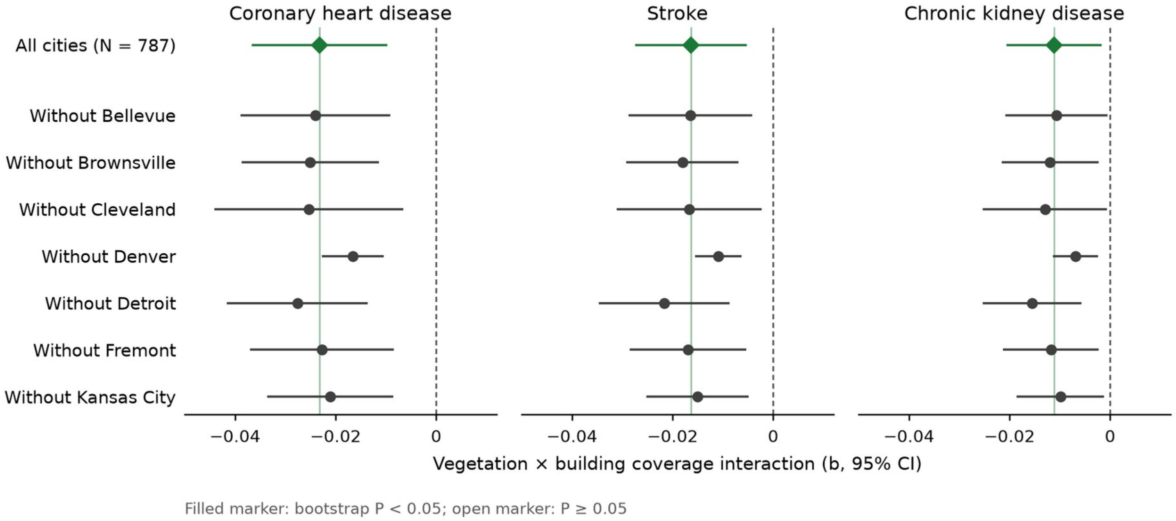

**Figure S3.** Leave-one-city-out estimates of the vegetation × building coverage interaction. The top row in each panel is the full-sample estimate ($N = 787$); each subsequent row omits one city and refits the primary model. Bars are 95% confidence intervals from cluster-robust standard errors; filled markers indicate wild cluster bootstrap $P < 0.05$. Numeric results are given in Table S3.

**Table S1.** Vegetation × building-coverage interaction: primary analysis. Interaction coefficients, asymptotic and wild cluster bootstrap p-values (city fixed effects, $G = 7$), and marginal effects of vegetation at low (p10) and high (p90) building coverage with 95% confidence intervals. * $p < 0.05$; † $p < 0.10$.

| Outcome | β | SE | p (asymp.) | p (bootstrap) | ME low building (p10) | ME high building (p90) |
|---|---|---|---|---|---|---|
| Coronary Heart Disease | -0.0232 | 0.0069 | <0.001 | 0.014* | +0.0080 (-0.0082 to +0.0242) | -0.0474 (-0.0824 to -0.0124) |
| Stroke | -0.0163 | 0.0057 | 0.004 | 0.018* | +0.0135 (-0.0041 to +0.0311) | -0.0255 (-0.0593 to +0.0082) |
| Chronic Kidney Disease | -0.0112 | 0.0048 | 0.020 | 0.014* | +0.0112 (-0.0005 to +0.0229) | -0.0155 (-0.0430 to +0.0120) |

**Table S2.** Vegetation × median-income interaction (specificity check). Interaction coefficient, standard error, asymptotic p-value, and likelihood-ratio test for the vegetation × median-income term in the primary within-city specification. All terms non-significant, supporting building coverage rather than income as the moderating factor.

| Outcome | β (interaction) | SE | p | LRT p |
|---|---|---|---|---|
| Coronary Heart Disease | -0.0016 | 0.0041 | 0.697 | 0.819 |
| Stroke | -0.0039 | 0.0048 | 0.419 | 0.557 |
| Chronic Kidney Disease | -0.0032 | 0.0039 | 0.399 | 0.556 |

**Table S3.** Leave-one-city-out sensitivity analyses for the vegetation × building-coverage interaction. The primary full-sample estimate is compared with a leave-one-city-out analysis omitting each of the seven cities in turn ($G = 6$ clusters per exclusion). Bootstrap p-values use the six-point weight distribution. * $p < 0.05$; † $p < 0.10$.

| Sample | Outcome | β | SE | p (asymp.) | p (bootstrap) |
|---|---|---|---|---|---|
| **Full sample (reference)** | | | | | |
| Full Sample (N=787) | CHD | -0.0232 | 0.0069 | <0.001 | 0.014* |
| Full Sample (N=787) | Stroke | -0.0163 | 0.0057 | 0.004 | 0.018* |

| | | | | | |
|---|---|---|---|---|---|
| Full Sample (N=787) | CKD | -0.0112 | 0.0048 | 0.020 | 0.014* |
| **Exclude Bellevue (N=759, G=6)** | | | | | |
| Excl. Bellevue (N=759, G=6) | CHD | -0.0241 | 0.0076 | 0.002 | 0.031* |
| Excl. Bellevue (N=759, G=6) | Stroke | -0.0164 | 0.0063 | 0.009 | 0.040* |
| Excl. Bellevue (N=759, G=6) | CKD | -0.0107 | 0.0052 | 0.038 | 0.032* |
| **Exclude Brownsville (N=739, G=6)** | | | | | |
| Excl. Brownsville (N=739, G=6) | CHD | -0.0250 | 0.0070 | <0.001 | 0.014* |
| Excl. Brownsville (N=739, G=6) | Stroke | -0.0180 | 0.0057 | 0.002 | 0.015* |
| Excl. Brownsville (N=739, G=6) | CKD | -0.0119 | 0.0049 | 0.015 | 0.014* |
| **Exclude Cleveland (N=612, G=6)** | | | | | |
| Excl. Cleveland (N=612, G=6) | CHD | -0.0253 | 0.0096 | 0.008 | 0.021* |
| Excl. Cleveland (N=612, G=6) | Stroke | -0.0167 | 0.0074 | 0.023 | 0.028* |
| Excl. Cleveland (N=612, G=6) | CKD | -0.0130 | 0.0063 | 0.040 | 0.019* |
| **Exclude Denver (N=644, G=6)** | | | | | |
| Excl. Denver (N=644, G=6) | CHD | -0.0166 | 0.0031 | <0.001 | 0.017* |
| Excl. Denver (N=644, G=6) | Stroke | -0.0109 | 0.0024 | <0.001 | 0.020* |
| Excl. Denver (N=644, G=6) | CKD | -0.0069 | 0.0023 | 0.003 | 0.021* |
| **Exclude Detroit (N=496, G=6)** | | | | | |
| Excl. Detroit (N=496, G=6) | CHD | -0.0276 | 0.0071 | <0.001 | 0.033* |
| Excl. Detroit (N=496, G=6) | Stroke | -0.0217 | 0.0066 | 0.001 | 0.037* |
| Excl. Detroit (N=496, G=6) | CKD | -0.0155 | 0.0050 | 0.002 | 0.028* |
| **Exclude Fremont (N=744, G=6)** | | | | | |
| Excl. Fremont (N=744, G=6) | CHD | -0.0227 | 0.0073 | 0.002 | 0.029* |
| Excl. Fremont | Stroke | -0.0169 | 0.0059 | 0.004 | 0.035* |

| | | | | | |
|---|---|---|---|---|---|
| (N=744, G=6) | | | | | |
| Excl. Fremont (N=744, G=6) | CKD | -0.0118 | 0.0049 | 0.015 | 0.027* |
| **Exclude Kansas City (N=728, G=6)** | | | | | |
| Excl. Kansas City (N=728, G=6) | CHD | -0.0211 | 0.0064 | <0.001 | 0.019* |
| Excl. Kansas City (N=728, G=6) | Stroke | -0.0151 | 0.0052 | 0.004 | 0.029* |
| Excl. Kansas City (N=728, G=6) | CKD | -0.0099 | 0.0044 | 0.026 | 0.020* |

**Table S4.** Variance inflation factors for all predictors in the combined model. Values below 5 are conventionally considered acceptable; Hispanic (5.15) and non-Hispanic Black (5.09) are marginally above this threshold and were addressed by the sensitivity analysis in Table S5.

| Variable | VIF |
|---|---|
| Non-Hispanic Black | 5.09 |
| Median Household Income | 3.98 |
| Less than High School | 4.20 |
| Hispanic | 5.15 |
| Below Poverty Line | 4.07 |
| Renter-Occupied Housing | 1.89 |
| Total Population | 1.73 |
| Road Coverage | 1.28 |
| Building Coverage | 1.38 |
| Median Age | 1.45 |
| Vegetation Coverage | 1.33 |
| Male | 1.17 |

**Table S5.** Collinearity sensitivity analysis: key associations with and without non-Hispanic Black.

Because the non-Hispanic Black percentage was among the predictors with the highest variance inflation (VIF = 5.09; Table S4), the primary within-city models were refit excluding it.

| Association | Full model b (p) | Excl. NH-Black b (p) |
|---|---|---|
| Veg × Building interaction (CHD) | -0.0232 (<0.001)* | -0.0246 (<0.001)* |
| Veg × Building interaction (Stroke) | -0.0163 (0.004)* | -0.0233 (0.024)* |
| Veg × Building interaction (CKD) | -0.0112 (0.020)* | -0.0166 (0.051)† |

| | | |
|---|---|---|
| Road coverage (Stroke) | +0.0168 (0.027)* | +0.0345 (0.008)* |
| Road coverage (CKD) | +0.0155 (0.021)* | +0.0292 (0.006)* |

**Table S6.** SAM3 segmentation accuracy against manually corrected reference masks (50 randomly sampled tiles). IoU is pooled intersection-over-union, with 95% bootstrap confidence intervals; ACE is mean absolute coverage error in percentage points. Overall is the mean across the three classes.

| Class | Pooled IoU (95% CI) | Mean ACE (pp) |
|---|---|---|
| Buildings | 0.989 (0.980–0.996) | 0.1 |
| Roads | 0.903 (0.861–0.938) | 0.7 |
| Vegetation | 0.845 (0.743–0.910) | 2.4 |
| Overall | 0.912 | 1.1 |

**Table S7.** Vegetation × building-coverage interaction under Conley spatial HAC standard errors. Conley standard errors do not rely on the number of city clusters, providing inference that is not sensitive to the small number of clusters in the primary specification. The interaction coefficient is identical across cutoffs by construction; only the standard error varies. Residual Moran's I (8-nearest-neighbor weights) was 0.123 for CHD, 0.131 for stroke, and 0.114 for CKD (all $p = 0.001$). * $p < 0.05$; † $p < 0.10$.

| Outcome | Cutoff (km) | $\beta$ | Conley SE | p |
|---|---|---|---|---|
| Coronary Heart Disease | 5 | -0.0232 | 0.0070 | <0.001 * |
| Coronary Heart Disease | 10 | -0.0232 | 0.0070 | <0.001 * |
| Coronary Heart Disease | 25 | -0.0232 | 0.0056 | <0.001 * |
| Coronary Heart Disease | 50 | -0.0232 | 0.0064 | <0.001 * |
| Stroke | 5 | -0.0163 | 0.0065 | 0.012 * |
| Stroke | 10 | -0.0163 | 0.0068 | 0.016 * |
| Stroke | 25 | -0.0163 | 0.0050 | 0.001 * |
| Stroke | 50 | -0.0163 | 0.0053 | 0.002 * |
| Chronic Kidney Disease | 5 | -0.0112 | 0.0055 | 0.044 * |
| Chronic Kidney Disease | 10 | -0.0112 | 0.0056 | 0.048 * |
| Chronic Kidney Disease | 25 | -0.0112 | 0.0042 | 0.008 * |

| | | | | |
|---|---|---|---|---|
| Chronic Kidney Disease | 50 | -0.0112 | 0.0045 | 0.012 * |

**Table S8.** Vegetation × building-coverage interaction using CDC PLACES 2022 outcomes, compared with the primary 2021-release estimates. The same 787 census tracts and identical model specification were used; the 2022 release reports on the same 2010 tract geography, so no crosswalk was required. * $p < 0.05$; † $p < 0.10$.

| Outcome | 2021 β | 2021 p (bootstrap) | 2022 β | 2022 SE | 2022 p (asymp.) | 2022 p (bootstrap) |
|---|---|---|---|---|---|---|
| Coronary Heart Disease | -0.0232 | 0.014* | -0.0234 | 0.0064 | <0.001 | 0.014* |
| Stroke | -0.0163 | 0.018* | -0.0166 | 0.0054 | 0.002 | 0.016* |
| Chronic Kidney Disease | -0.0112 | 0.014* | -0.0139 | 0.0053 | 0.008 | 0.013* |

**Table S9.** Vegetation × building-coverage interaction with exposures restricted to tiles containing built structures or roads. Tiles with neither buildings nor roads (24% of tiles) are excluded; all 787 tracts are retained. Bootstrap p-values use the six-point weight distribution. * $p < 0.05$.

| Outcome | β | SE | p (asymp.) | p (bootstrap) |
|---|---|---|---|---|
| Coronary Heart Disease | -0.0225 | 0.0072 | 0.002 | 0.019 * |
| Stroke | -0.0156 | 0.0059 | 0.008 | 0.029 * |
| Chronic Kidney Disease | -0.0103 | 0.0050 | 0.041 | 0.031 * |

**Table S10.** Comparison of SAM3 vegetation coverage with tract-mean MODIS NDVI (2019 annual average) in the 713 tracts with an available NDVI value. (a) Pearson correlation between the two exposures. (b) Vegetation × building-coverage interaction with each exposure, using the primary specification (city fixed effects); bootstrap p-values use the six-point weight distribution. * $p < 0.05$; † $p < 0.10$.

**(a)** Correlation

| Group | n | r |
|---|---|---|

| | | |
|---|---|---|
| All tracts | 713 | 0.25 |
| Within city (city-demeaned) | 713 | 0.02 |
| Bellevue | 27 | 0.60 |
| Brownsville | 45 | 0.56 |
| Cleveland | 146 | 0.36 |
| Denver | 136 | -0.14 |
| Detroit | 262 | -0.31 |
| Fremont | 42 | 0.21 |
| Kansas City | 55 | 0.01 |

**(b)** Interaction models

| Outcome | Exposure | $\beta$ | SE | p (asymp.) | p (bootstrap) |
|---|---|---|---|---|---|
| Coronary Heart Disease | SAM3 vegetation | -0.0229 | 0.0071 | 0.001 | 0.013 * |
| | MODIS NDVI | +0.0022 | 0.0075 | 0.771 | 0.748 |
| Stroke | SAM3 vegetation | -0.0156 | 0.0061 | 0.010 | 0.017 * |
| | MODIS NDVI | +0.0033 | 0.0063 | 0.600 | 0.602 |
| Chronic Kidney Disease | SAM3 vegetation | -0.0114 | 0.0050 | 0.024 | 0.011 * |
| | MODIS NDVI | +0.0035 | 0.0049 | 0.471 | 0.505 |
